# Blood pressure control among registered patients and premature cardiovascular mortality across Colombian departments: the PULSO ecological panel study, 2021–2023

**DOI:** 10.64898/2026.12.03.26369622

**Authors:** Julieth Nieto, Paris Vergara, Juliana Leal, Juan Camilo García, Kevin Mora Baños

**Author notes:** Correspondence: Kevin Mora Baños, MD. Department of Internal Medicine, Universidad del Norte, Km 5 Vía Puerto Colombia, Barranquilla, Atlántico, Colombia.

## Abstract

**Background:** Colombia’s High-Cost Account (CAC) reports, for every department, the proportion of registered hypertensive patients with controlled blood pressure, but whether this indicator reflects population cardiovascular outcomes is unknown.

**Objectives:** To assess whether registry-based blood pressure control, registration coverage and population-level control are associated with premature cardiovascular mortality across Colombian departments.

**Methods:** Ecological panel of 33 departments in 2021–2023 (99 department-years) linking CAC indicators with national vital statistics. The outcome was death at ages 30–69 years from ischaemic heart, cerebrovascular, hypertensive disease or heart failure. Exposures were control (<140/90 mmHg) among registered patients, registered patients per 100 adults aged ≥30 years and controlled patients per 100 adults. Negative binomial within–between models used indirect age–sex standardisation, year fixed effects and department-clustered errors.

**Results:** Registered patients rose from 4.89 to 5.65 million and national control ranged from 64% to 71%. Departmental control ranged from 36% (Amazonas) to 74% (Caldas) and was strongly correlated with registration (Spearman ρ = 0.77). Among 59 291 premature cardiovascular deaths, control was not associated with mortality between departments (incidence rate ratio [IRR] per 10 points 0.99; 95% CI 0.91–1.07) or within departments over time (0.99; 0.92–1.06). Registration and population-level control were not associated with lower mortality. In an exploratory model including both indicators, higher control was associated with lower mortality (IRR 0.92; 0.84–1.00) and higher registration with higher mortality (1.11; 1.03–1.20).

**Conclusions:** The registry control indicator mainly tracks detection and, on its own, did not predict premature cardiovascular mortality. Population-level control and detection should be reported alongside it.

**LAY SUMMARY:**

- Colombia publishes, for every department, the share of registered hypertensive patients whose blood pressure is controlled, and this figure is used to judge performance.
- We compared this indicator with deaths from heart disease and stroke before age 70 in 33 departments between 2021 and 2023.
- Departments that registered more patients also reported better control, and control alone did not predict mortality; the most remote departments registered and controlled the fewest patients.
- Health authorities should also measure how many people with hypertension are found and controlled in the whole population, as the WHO HEARTS programme recommends.

Graphical abstract.
The PULSO study: the registered hypertension cascade in Colombia in 2023, departmental blood pressure control and premature cardiovascular mortality, and associations between control and mortality, 2021–2023.

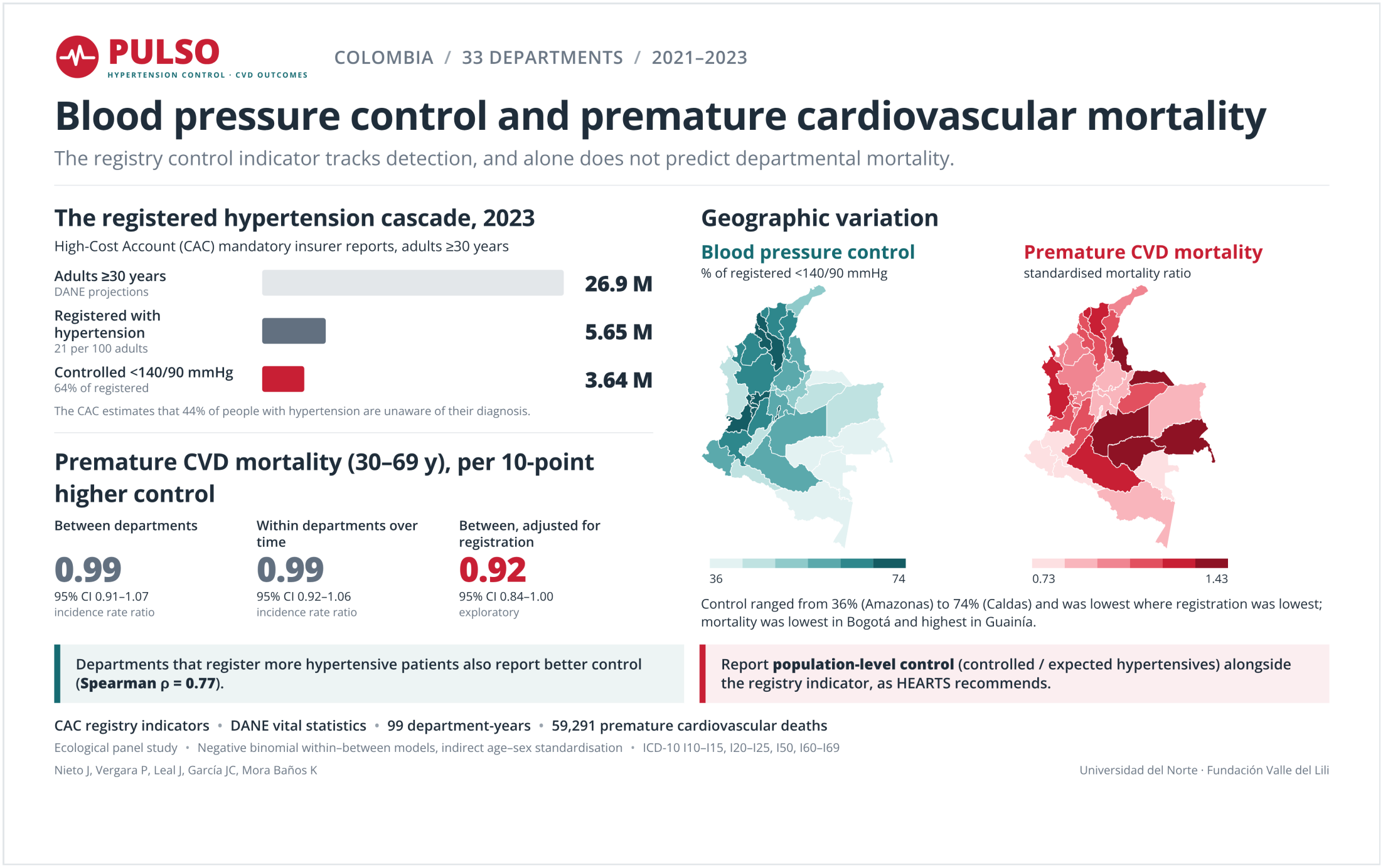

## INTRODUCTION

Raised blood pressure is the leading modifiable risk factor for death worldwide (1,2). Lowering systolic blood pressure by 10 mmHg reduces major cardiovascular events by about one-fifth across levels of baseline risk (3,4), yet fewer than one in four people with hypertension in middle-income countries have their blood pressure controlled (1). In Colombia, the Prospective Urban Rural Epidemiology (PURE) study found that only about half of people with hypertension were aware of their diagnosis, with worse detection and control among men, younger, rural and less educated people (5).

Colombia has an unusual source of information for monitoring hypertension care. Since 2008, all health insurers must report every person they diagnose with hypertension, diabetes or chronic kidney disease to the High-Cost Account (Cuenta de Alto Costo, CAC), which publishes yearly indicators by department (6). More than 6 million people with hypertension are now registered, and the CAC estimates that 44% of people with hypertension are unaware of their diagnosis, with the poorest results in the Amazon and Orinoquía regions (6,7). The proportion of registered patients with controlled blood pressure is the CAC’s flagship indicator and is used to rank insurers and territories.

An indicator of this kind is only useful for public health if it tracks population outcomes. Control measured among diagnosed patients can be high in places where few people are diagnosed, and the WHO HEARTS initiative recommends population-level control, the proportion of all people with hypertension whose blood pressure is controlled, as the metric of programme performance (8–10). Whether the registry indicator, or a population-level version derived from it, is associated with cardiovascular mortality has not been evaluated.

In the PULSO study (Population-level Uncontrolled hypertension and Lethality Study of Outcomes), we assessed whether blood pressure control among registered patients, registration coverage and population-level control were associated with premature cardiovascular mortality across Colombian departments, separating differences between departments from changes within departments over time.

## METHODS

### Design and data sources

This ecological panel study included the 32 departments and the capital district of Bogotá (hereafter, 33 departments) over three years (2021–2023), giving 99 department-years; the national mortality trend was described from 2015. It is reported according to STROBE and its RECORD extension (11,12) (Supplementary Table S3). We used three public sources: the CAC historical series of risk-management and morbidity indicators for hypertension, diabetes and chronic kidney disease (periods 2020–2024) (6,13); the anonymised microdata of all non-fetal deaths registered by the National Administrative Department of Statistics (DANE) from 2015 to 2023; and DANE population projections by department, sex and single year of age. The CAC departmental series for the hypertensive population starts in 2021, and DANE mortality microdata were available up to 2023, which defined the panel.

### Exposures

Blood pressure control was the CAC indicator nefro_01: the number of registered hypertensive patients with blood pressure <140/90 mmHg at the last measurement in the reporting semester divided by all registered hypertensive patients (13). Registration coverage was the number of registered hypertensive patients per 100 adults aged ≥30 years, a proxy for detection. The population control index was the number of registered patients with controlled blood pressure per 100 adults aged ≥30 years, which approximates population-level control when the denominator of expected hypertensive adults cannot be estimated from department-level surveys (8,14). Control was expressed per 10 percentage points and the other two exposures per 5 per 100 adults.

### Outcome

The outcome was premature cardiovascular death, defined as death at ages 30–69 years with an underlying cause of ischaemic heart disease (ICD-10 I20–I25), cerebrovascular disease (I60–I69), hypertensive disease (I10–I15) or heart failure (I50), assigned to the department of residence, in line with the Sustainable Development Goal target 3.4 (15). Age-standardised rates used the WHO standard population (16), and expected deaths were obtained by indirect standardisation with national age- and sex-specific rates for 2021–2023. In sensitivity analyses, deaths with ill-defined cardiovascular codes (I46, I47.2, I49.0, I49.9, I51.4–I51.6, I51.9, I70.9, I99, R96–R99) were redistributed proportionally within department, year, sex and age group (17).

### Statistical analysis

National age-standardised rates were summarised by year, with the annual percentage change (APC) for 2015–2019 estimated by Poisson regression. For the panel, we fitted negative binomial regression of observed deaths with the logarithm of expected deaths as offset. Each exposure was decomposed into its department mean over the period (between-department component, centred) and the yearly deviation from that mean (within-department component), a hybrid specification that yields fixed-effects within estimates while retaining between-department contrasts (18,19). Models included year fixed effects and the proportion of adults aged ≥30 years who were aged ≥60 years to account for residual age structure; standard errors were clustered by department. Because control and registration were strongly correlated, we fitted a joint model including both, which we considered exploratory.

Sensitivity analyses included redistribution of ill-defined codes, a one-year lag between exposure and mortality, restriction to 2022– 2023, exclusion of departments with fewer than 20 000 registered patients, exclusion of Bogotá, models without age-structure adjustment and cause-specific models. Spearman’s ρ described cross-sectional correlations between department means. Analyses used Python 3.13 (pandas, statsmodels, SciPy).

## RESULTS

### Registered hypertension and control

Registered hypertensive patients increased from 4 890 174 in 2021 to 4 903 616 in 2022 and 5 649 061 in 2023 (18.9 to 21.0 per 100 adults aged ≥30 years), and national control was 66.0%, 70.6% and 64.4%, respectively; the population control index rose from 12.5 to 13.5 controlled patients per 100 adults. Mean departmental control ranged from 35.6% in Amazonas to 73.8% in Caldas (median 61.9%), registration from 2.5 per 100 adults in Vichada to 25.2 in Risaralda, and the population control index from 1.3 in Vaupés to 18.2 in Risaralda (Table 1, Figure 2). Control was strongly correlated with registration (Spearman ρ = 0.77; P < 0.001): the eight departments with fewer than 20 000 registered patients, in the Amazon, Orinoquía, San Andrés and Putumayo, had both the lowest registration and the lowest and most unstable control (Figure 3A).

**Table 1.**
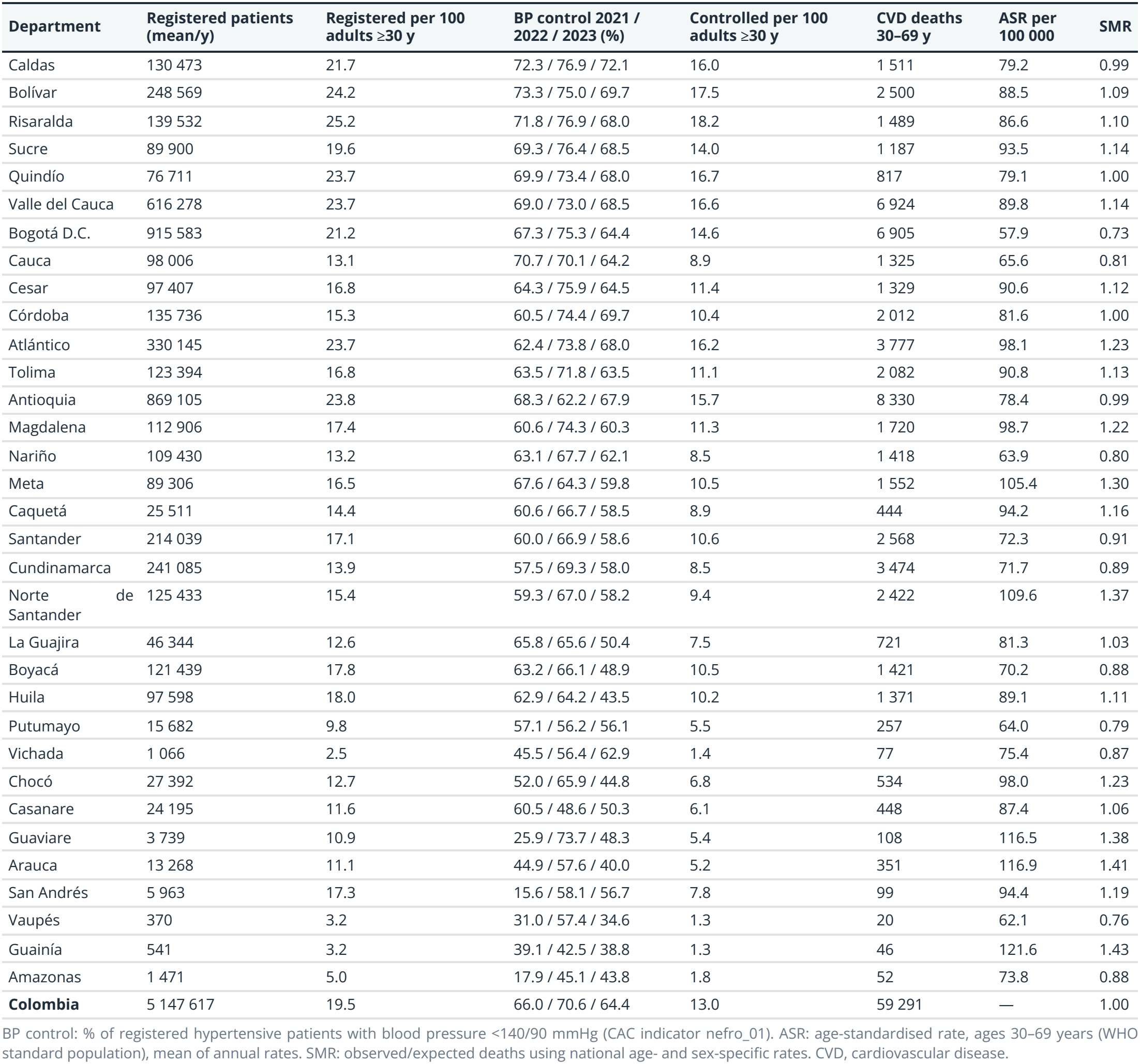
Registry indicators and premature cardiovascular mortality by department, 2021–2023 (ordered by blood pressure control).

| **Department** | **Registered patients (mean/y)** | **Registered per 100 adults ≥30 y** | **BP control 2021 / 2022 / 2023 (%)** | **Controlled per 100 adults ≥30 y** | **CVD deaths 30–69 y** | **ASR per 100 000** | **SMR** |
|---|---|---|---|---|---|---|---|
| Caldas | 130 473 | 21.7 | 72.3 / 76.9 / 72.1 | 16.0 | 1 511 | 79.2 | 0.99 |
| Bolívar | 248 569 | 24.2 | 73.3 / 75.0 / 69.7 | 17.5 | 2 500 | 88.5 | 1.09 |
| Risaralda | 139 532 | 25.2 | 71.8 / 76.9 / 68.0 | 18.2 | 1 489 | 86.6 | 1.10 |
| Sucre | 89 900 | 19.6 | 69.3 / 76.4 / 68.5 | 14.0 | 1 187 | 93.5 | 1.14 |
| Quindío | 76 711 | 23.7 | 69.9 / 73.4 / 68.0 | 16.7 | 817 | 79.1 | 1.00 |
| Valle del Cauca | 616 278 | 23.7 | 69.0 / 73.0 / 68.5 | 16.6 | 6 924 | 89.8 | 1.14 |
| Bogotá D.C. | 915 583 | 21.2 | 67.3 / 75.3 / 64.4 | 14.6 | 6 905 | 57.9 | 0.73 |
| Cauca | 98 006 | 13.1 | 70.7 / 70.1 / 64.2 | 8.9 | 1 325 | 65.6 | 0.81 |
| Cesar | 97 407 | 16.8 | 64.3 / 75.9 / 64.5 | 11.4 | 1 329 | 90.6 | 1.12 |
| Córdoba | 135 736 | 15.3 | 60.5 / 74.4 / 69.7 | 10.4 | 2 012 | 81.6 | 1.00 |
| Atlántico | 330 145 | 23.7 | 62.4 / 73.8 / 68.0 | 16.2 | 3 777 | 98.1 | 1.23 |
| Tolima | 123 394 | 16.8 | 63.5 / 71.8 / 63.5 | 11.1 | 2 082 | 90.8 | 1.13 |
| Antioquia | 869 105 | 23.8 | 68.3 / 62.2 / 67.9 | 15.7 | 8 330 | 78.4 | 0.99 |
| Magdalena | 112 906 | 17.4 | 60.6 / 74.3 / 60.3 | 11.3 | 1 720 | 98.7 | 1.22 |
| Nariño | 109 430 | 13.2 | 63.1 / 67.7 / 62.1 | 8.5 | 1 418 | 63.9 | 0.80 |
| Meta | 89 306 | 16.5 | 67.6 / 64.3 / 59.8 | 10.5 | 1 552 | 105.4 | 1.30 |
| Caquetá | 25 511 | 14.4 | 60.6 / 66.7 / 58.5 | 8.9 | 444 | 94.2 | 1.16 |
| Santander | 214 039 | 17.1 | 60.0 / 66.9 / 58.6 | 10.6 | 2 568 | 72.3 | 0.91 |
| Cundinamarca | 241 085 | 13.9 | 57.5 / 69.3 / 58.0 | 8.5 | 3 474 | 71.7 | 0.89 |
| Norte de Santander | 125 433 | 15.4 | 59.3 / 67.0 / 58.2 | 9.4 | 2 422 | 109.6 | 1.37 |
| La Guajira | 46 344 | 12.6 | 65.8 / 65.6 / 50.4 | 7.5 | 721 | 81.3 | 1.03 |
| Boyacá | 121 439 | 17.8 | 63.2 / 66.1 / 48.9 | 10.5 | 1 421 | 70.2 | 0.88 |
| Huila | 97 598 | 18.0 | 62.9 / 64.2 / 43.5 | 10.2 | 1 371 | 89.1 | 1.11 |
| Putumayo | 15 682 | 9.8 | 57.1 / 56.2 / 56.1 | 5.5 | 257 | 64.0 | 0.79 |
| Vichada | 1 066 | 2.5 | 45.5 / 56.4 / 62.9 | 1.4 | 77 | 75.4 | 0.87 |
| Chocó | 27 392 | 12.7 | 52.0 / 65.9 / 44.8 | 6.8 | 534 | 98.0 | 1.23 |
| Casanare | 24 195 | 11.6 | 60.5 / 48.6 / 50.3 | 6.1 | 448 | 87.4 | 1.06 |
| Guaviare | 3 739 | 10.9 | 25.9 / 73.7 / 48.3 | 5.4 | 108 | 116.5 | 1.38 |
| Arauca | 13 268 | 11.1 | 44.9 / 57.6 / 40.0 | 5.2 | 351 | 116.9 | 1.41 |
| San Andrés | 5 963 | 17.3 | 15.6 / 58.1 / 56.7 | 7.8 | 99 | 94.4 | 1.19 |
| Vaupés | 370 | 3.2 | 31.0 / 57.4 / 34.6 | 1.3 | 20 | 62.1 | 0.76 |
| Guainía | 541 | 3.2 | 39.1 / 42.5 / 38.8 | 1.3 | 46 | 121.6 | 1.43 |
| Amazonas | 1 471 | 5.0 | 17.9 / 45.1 / 43.8 | 1.8 | 52 | 73.8 | 0.88 |
| **Colombia** | 5 147 617 | 19.5 | 66.0 / 70.6 / 64.4 | 13.0 | 59 291 | — | 1.00 |

BP control: % of registered hypertensive patients with blood pressure <140/90 mmHg (CAC indicator nefro\_01). ASR: age-standardised rate, ages 30–69 years (WHO standard population), mean of annual rates. SMR: observed/expected deaths using national age- and sex-specific rates. CVD, cardiovascular disease.

### Premature cardiovascular mortality

Between 2015 and 2023, 163 340 premature cardiovascular deaths occurred (61.3% ischaemic heart disease, 25.6% cerebrovascular, 10.5% hypertensive disease and 2.6% heart failure). The age-standardised rate fell from 80.3 per 100 000 in 2015 to 74.8 in 2019 (APC −1.4%; 95% CI −2.0 to −0.8), rose to 89.1 in 2021 and fell to 71.7 in 2023 (Table 2, Figure 1). Ill-defined codes accounted for 1.3% of deaths at these ages. During the panel there were 59 291 deaths; departmental standardised mortality ratios ranged from 0.73 in Bogotá to 1.43 in Guainía (Figure 2C).

**Table 2.** Premature cardiovascular mortality (ages 30–69 years), Colombia, 2015–2023.

| **Year** | **Deaths** | **Age-standardised rate per 100 000 (SE)** | **With redistribution of ill-defined codes** |
|---|---|---|---|
| 2015 | 16 408 | 80.3 (0.6) | 81.7 |
| 2016 | 16 874 | 79.9 (0.6) | 81.2 |
| 2017 | 16 712 | 76.6 (0.6) | 77.7 |
| 2018 | 17 746 | 80.0 (0.6) | 81.3 |
| 2019 | 17 119 | 74.8 (0.6) | 75.7 |
| 2020 | 19 190 | 81.4 (0.6) | 82.2 |
| 2021 | 21 568 | 89.1 (0.6) | 89.9 |
| 2022 | 19 532 | 78.8 (0.6) | 79.6 |
| 2023 | 18 191 | 71.7 (0.5) | 72.4 |

Direct standardisation, WHO world standard population. Annual percentage change 2015–2019: -1.4% (95% CI -2.0 to -0.8).

**Figure 1.**
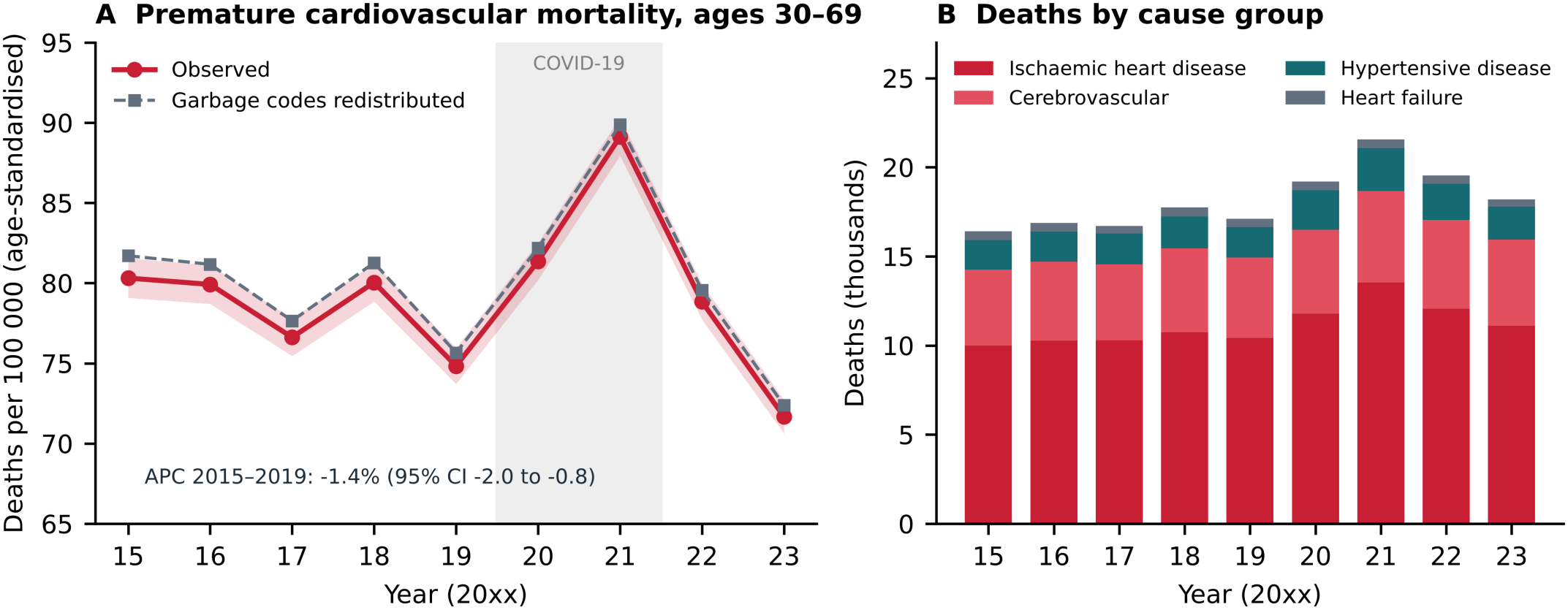
Premature cardiovascular mortality in Colombia, 2015–2023. (A) Age-standardised mortality at ages 30–69 years (WHO standard population) with 95% confidence intervals, with and without redistribution of ill-defined cardiovascular codes; the grey area marks the COVID-19 pandemic years. (B) Deaths by cause group.

**Figure 2.**
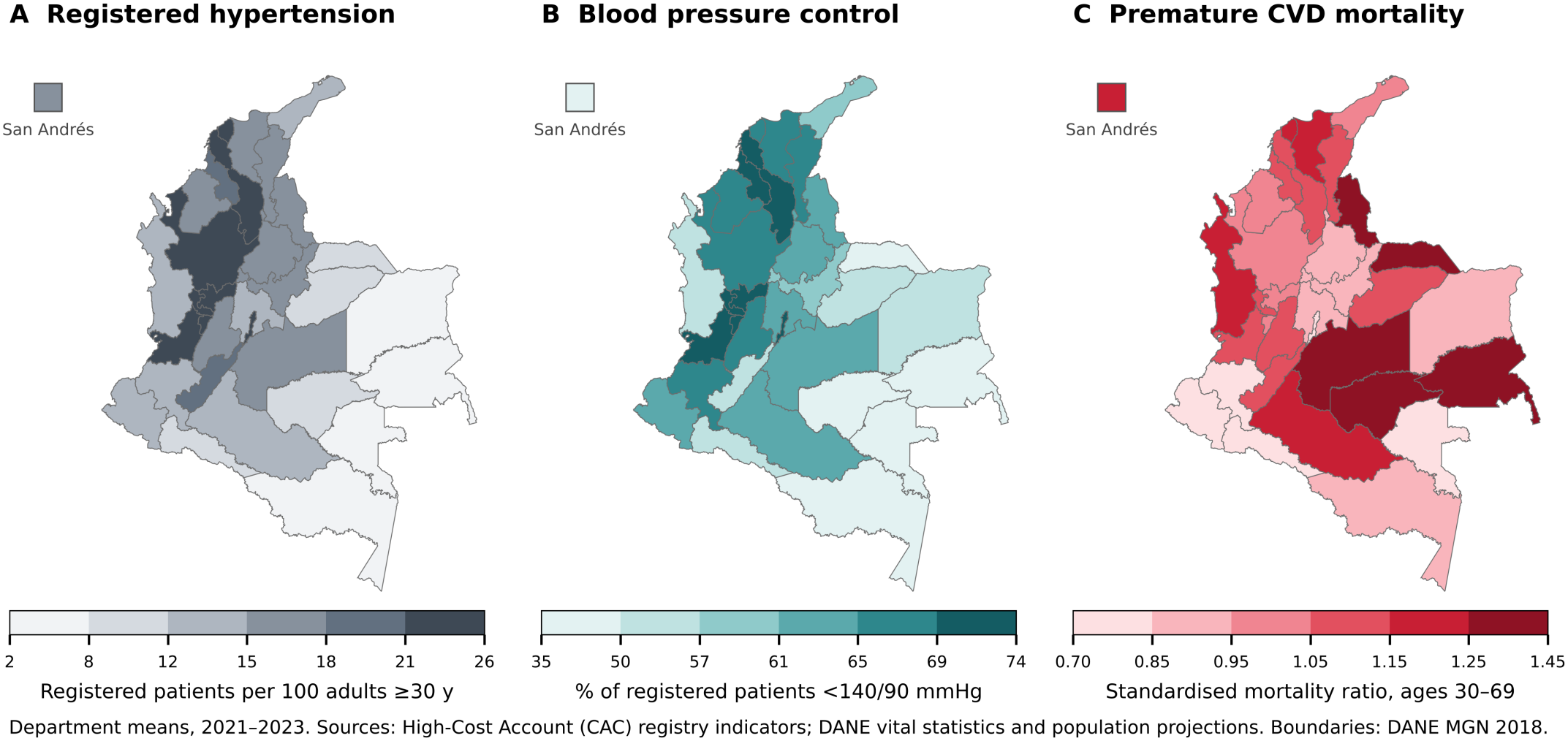
Registered hypertension, blood pressure control and premature cardiovascular mortality by department, 2021–2023. (A) Registered hypertensive patients per 100 adults aged ≥30 years. (B) Percentage of registered patients with blood pressure <140/90 mmHg. (C) Standardised mortality ratio for premature cardiovascular death (ages 30–69 years). Department means, 2021–2023.

### Associations with mortality

Control was not associated with premature cardiovascular mortality between departments (IRR per 10 points 0.99; 95% CI 0.91–1.07) or within departments over time (0.99; 0.92–1.06), nor were registration (between 1.06; 0.98–1.15) or the population control index (between 1.06; 0.96–1.16) (Table 3, Figure 4). Cross-sectionally, departmental control was not correlated with the standardised mortality ratio (ρ = −0.12; P = 0.49) (Figure 3B). Findings were consistent after redistribution of ill-defined codes, with a one-year lag, in 2022–2023, after excluding small departments or Bogotá, without age-structure adjustment and for each cause group (Supplementary Tables S1–S2, Supplementary Figure S1).

**Table 3.**
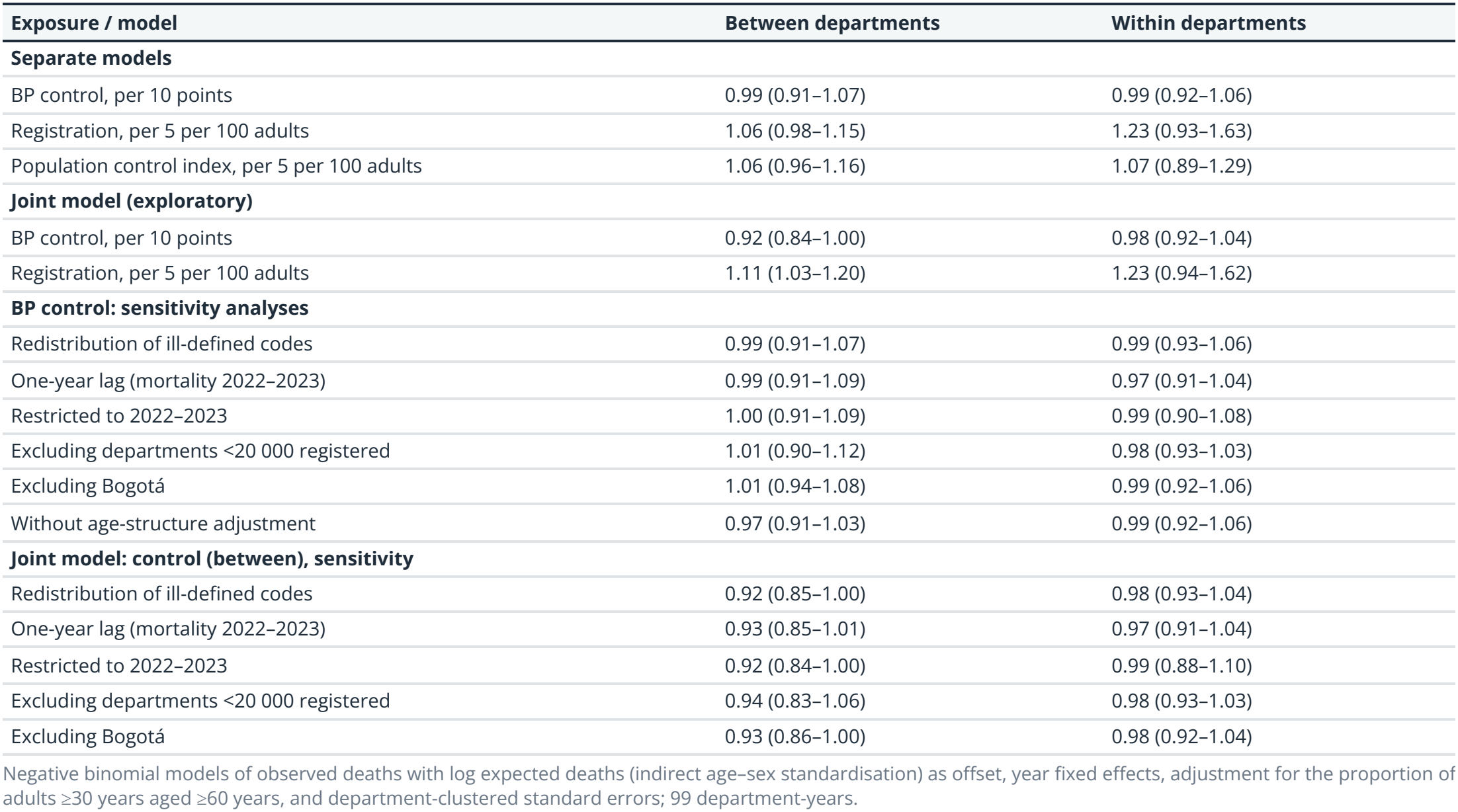
Associations of registry indicators with premature cardiovascular mortality: incidence rate ratios (95% CI).

| **Exposure / model** | **Between departments** | **Within departments** |
|---|---|---|
| **Separate models** |  |  |
| BP control, per 10 points | 0.99 (0.91–1.07) | 0.99 (0.92–1.06) |
| Registration, per 5 per 100 adults | 1.06 (0.98–1.15) | 1.23 (0.93–1.63) |
| Population control index, per 5 per 100 adults | 1.06 (0.96–1.16) | 1.07 (0.89–1.29) |
| **Joint model (exploratory)** |  |  |
| BP control, per 10 points | 0.92 (0.84–1.00) | 0.98 (0.92–1.04) |
| Registration, per 5 per 100 adults | 1.11 (1.03–1.20) | 1.23 (0.94–1.62) |
| **BP control: sensitivity analyses** |  |  |
| Redistribution of ill-defined codes | 0.99 (0.91–1.07) | 0.99 (0.93–1.06) |
| One-year lag (mortality 2022–2023) | 0.99 (0.91–1.09) | 0.97 (0.91–1.04) |
| Restricted to 2022–2023 | 1.00 (0.91–1.09) | 0.99 (0.90–1.08) |
| Excluding departments <20 000 registered | 1.01 (0.90–1.12) | 0.98 (0.93–1.03) |
| Excluding Bogotá | 1.01 (0.94–1.08) | 0.99 (0.92–1.06) |
| Without age-structure adjustment | 0.97 (0.91–1.03) | 0.99 (0.92–1.06) |
| **Joint model: control (between), sensitivity** |  |  |
| Redistribution of ill-defined codes | 0.92 (0.85–1.00) | 0.98 (0.93–1.04) |
| One-year lag (mortality 2022–2023) | 0.93 (0.85–1.01) | 0.97 (0.91–1.04) |
| Restricted to 2022–2023 | 0.92 (0.84–1.00) | 0.99 (0.88–1.10) |
| Excluding departments <20 000 registered | 0.94 (0.83–1.06) | 0.98 (0.93–1.03) |
| Excluding Bogotá | 0.93 (0.86–1.00) | 0.98 (0.92–1.04) |

Negative binomial models of observed deaths with log expected deaths (indirect age–sex standardisation) as offset, year fixed effects, adjustment for the proportion of adults ≥30 years aged ≥60 years, and department-clustered standard errors; 99 department-years.

**Figure 3.**
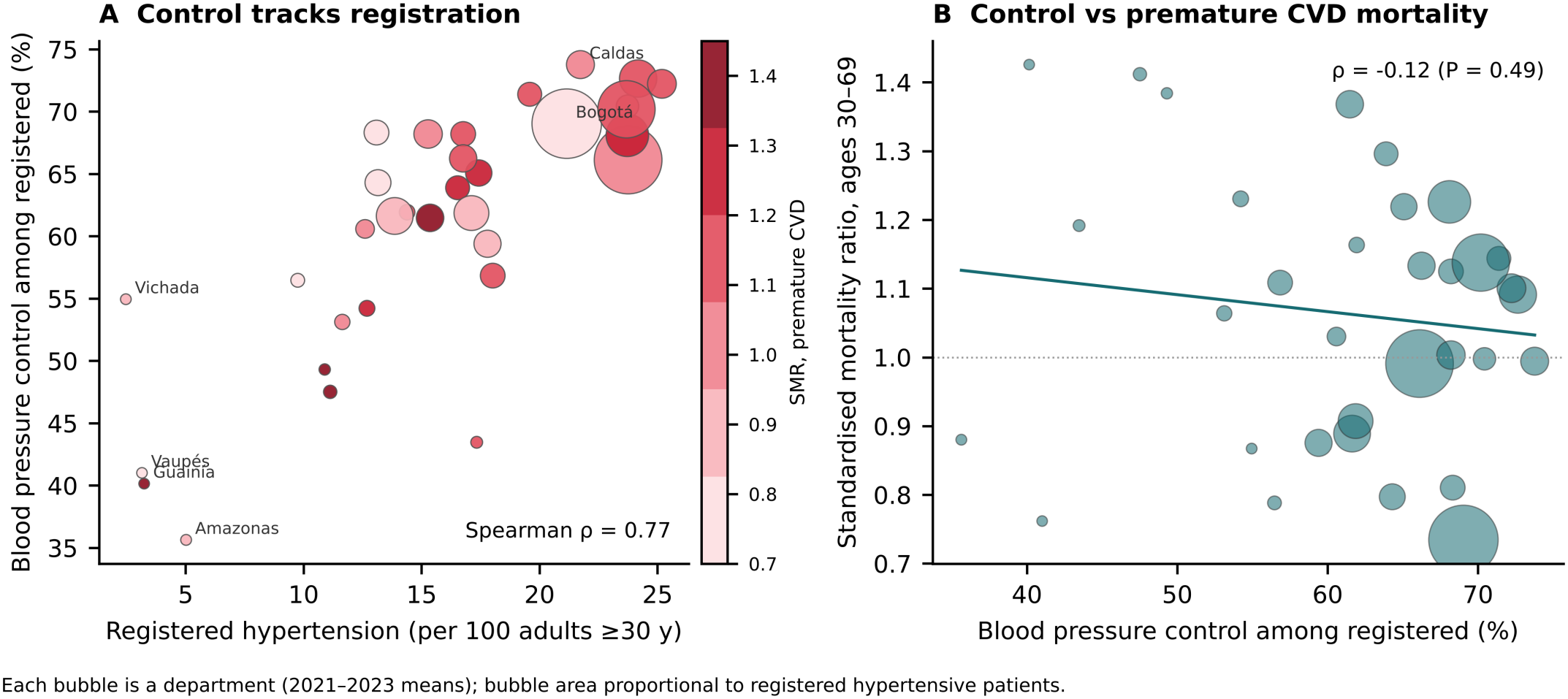
Blood pressure control tracks registration. (A) Departmental control among registered patients versus registration coverage; colour indicates the standardised mortality ratio. (B) Control versus the standardised mortality ratio. Bubble area is proportional to the number of registered patients.

**Figure 4.**
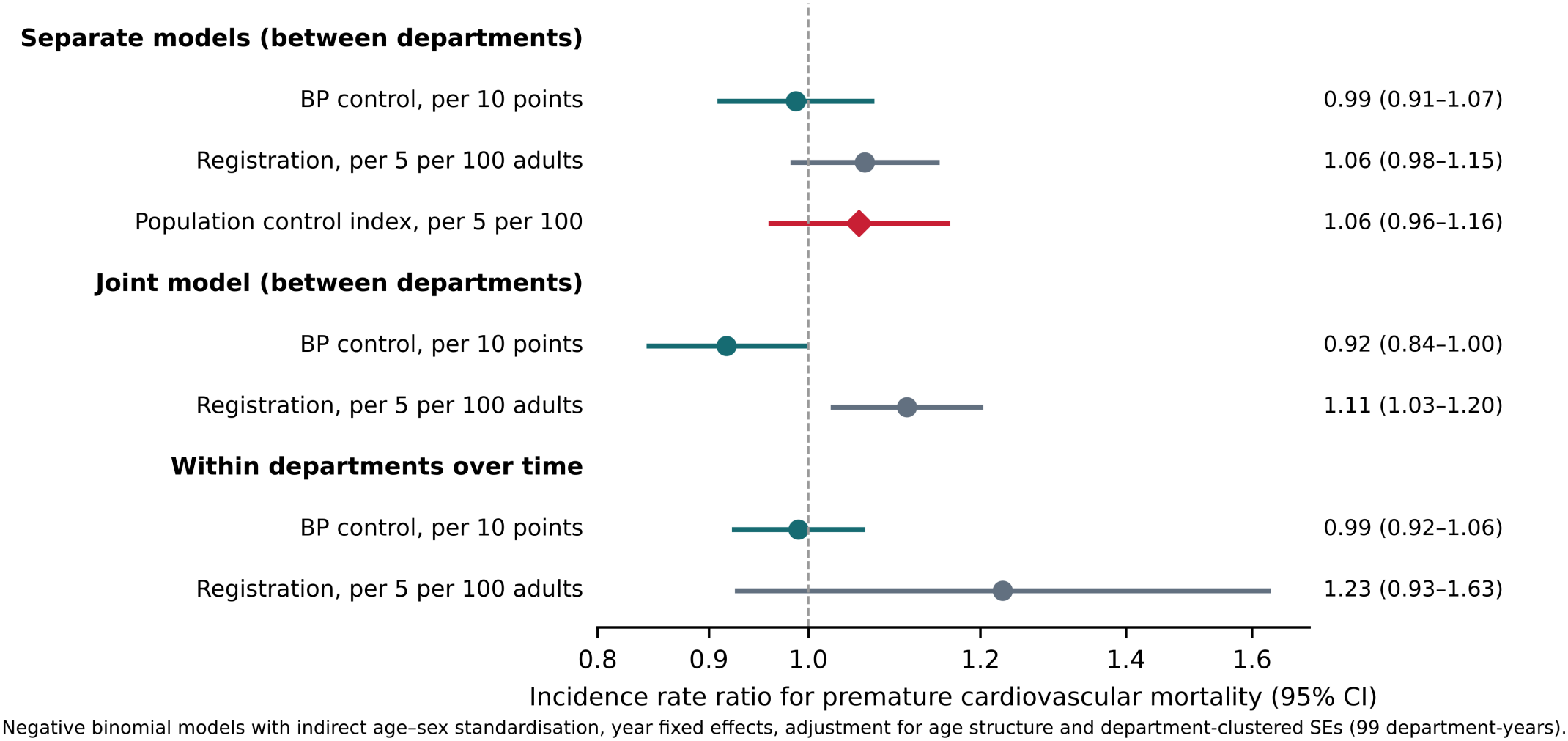
Associations of registry indicators with premature cardiovascular mortality. Incidence rate ratios (95% CI) from negative binomial within–between models with indirect age–sex standardisation, year fixed effects, adjustment for age structure and department-clustered standard errors (99 department-years). The joint model includes control and registration simultaneously and is exploratory.

In the exploratory joint model, at a given level of registration, departments with 10 points higher control had 8% lower premature cardiovascular mortality (IRR 0.92; 95% CI 0.84–1.00), whereas departments with 5 more registered patients per 100 adults had 11% higher mortality (1.11; 1.03–1.20); within-department associations remained null (variance inflation factor 2.7). The direction of these associations was stable across sensitivity analyses, although confidence intervals for control included 1 in four of five (Table 3).

## DISCUSSION

In this national ecological panel, the CAC indicator of blood pressure control among registered patients did not predict premature cardiovascular mortality across Colombian departments, either between departments or within departments over time. Control was strongly correlated with registration coverage, so that the indicator largely reflects how many patients a territory detects and follows. Only after accounting for registration did higher control show a borderline association with lower mortality, whereas registration itself was associated with higher mortality.

### Why the registry indicator does not track mortality

The control indicator is conditional on being diagnosed, registered and measured. Departments with mature primary-care networks register more patients, measure them more often and record better control, whereas in remote departments few patients enter the registry and those who do are less often measured. Registration therefore acts as a confounder of the control–mortality association: in this setting it probably captures both better access to care and a larger underlying burden of hypertension and cardiovascular disease, which explains its positive association with mortality in the joint model. The population control index, which combines detection and control, did not resolve this problem because its denominator, adults aged ≥30 years, does not account for departmental differences in true hypertension prevalence, which are not measured by department-level surveys (5,14).

Other explanations are plausible. Blood pressure values are reported by insurers, and year-to-year swings of more than 20 points in small departments suggest measurement error that would attenuate associations. Premature cardiovascular mortality also depends on tobacco use, diabetes, socioeconomic deprivation and access to reperfusion for myocardial infarction and stroke, which vary across departments. Finally, three years are a short period in which to observe mortality effects of changes in control, and the panel included the 2021 peak of excess mortality during the COVID-19 pandemic.

### Comparison with previous studies

National registry control (64–71%) is far higher than population-based estimates for Colombia, in which about one-third of treated people and fewer than one in four of all people with hypertension were controlled (1,5), confirming that the registry describes a selected population. The geographic gradient we observed, with the lowest registration and control in the Amazon and Orinoquía regions, matches CAC reports (6,7). Community interventions in Colombia and Malaysia that combined non-physician health workers, simple treatment protocols and free medicines improved control and reduced cardiovascular risk (20), and the HEARTS model, implemented in Colombia since 2019, uses population-level control as its principal metric (8,9).

### Implications

The CAC control indicator is useful for insurers’ risk management but should not be used on its own as a population outcome target. We recommend that the CAC report registration coverage and an estimate of population-level control alongside it, using department-level prevalence from national surveys when available; that territorial targets reward detection as well as control, since a department can improve its indicator by registering fewer, healthier patients; and that blood pressure reporting be audited for completeness and plausibility.

Longer series, now available through 2024 for the CAC, will allow these analyses to be repeated with greater power.

### Strengths and limitations

Strengths include the use of the complete official CAC departmental series and national death microdata, indirect age–sex standardisation, separation of between- and within-department associations and extensive sensitivity analyses. As an ecological study, associations apply to departments and not to individuals (21). The panel was short, limiting within-department variation and power; confidence intervals were compatible with a modest protective association of control. The exposure excludes undiagnosed and unregistered people, and blood pressure is reported by insurers. The CAC reporting period (July to June) does not coincide with the calendar year of mortality, which we addressed with a lagged analysis. We could not adjust for tobacco use, diabetes or poverty because comparable annual department-level series were not available. The joint model was exploratory and its findings should be confirmed.

## CONCLUSIONS

Between 2021 and 2023, the proportion of registered hypertensive patients with controlled blood pressure did not predict premature cardiovascular mortality across Colombian departments. The indicator mainly tracks detection, and departments with the weakest health systems registered and controlled the fewest patients. Population-level measures of detection and control should be reported alongside the registry indicator to guide hypertension programmes.

## Data Availability

All the data will avalaible with direct contact to main author

## DECLARATIONS

### Ethics and consent

The study used only aggregated indicators and anonymised, publicly available vital-statistics microdata, without personal identifiers or contact with individuals, and was conducted in accordance with the Declaration of Helsinki. Under Article 11(a) of Resolution 8430 of 1993 of the Colombian Ministry of Health, it is classified as research without risk (retrospective documentary research); ethics committee approval and informed consent were therefore not required.

### Data accessibility statement

All input data are publicly available from the CAC (HIGIA platform) and DANE (national microdata archive). The analytic department-year dataset and the complete analysis code are provided as Supplementary Data S1 and S2 and will be deposited in a public repository with a persistent identifier upon acceptance.

### Author contributions

J.N. (first author): conceptualisation, investigation, writing (original draft). P.V., J.L. and J.C.G.: investigation, clinical interpretation, writing (review and editing). K.M.B. (senior and corresponding author): conceptualisation, data curation, formal analysis, methodology, visualisation, supervision, writing (review and editing). All authors approved the final version.

## Acknowledgements

The authors thank the High-Cost Account and DANE for making their data publicly available. A large language model (Claude, Anthropic) assisted with data retrieval scripts, statistical programming and language editing; the authors reviewed all code, verified every result against the source data and take full responsibility for the content.

## Supplementary Material

**Table S1.**
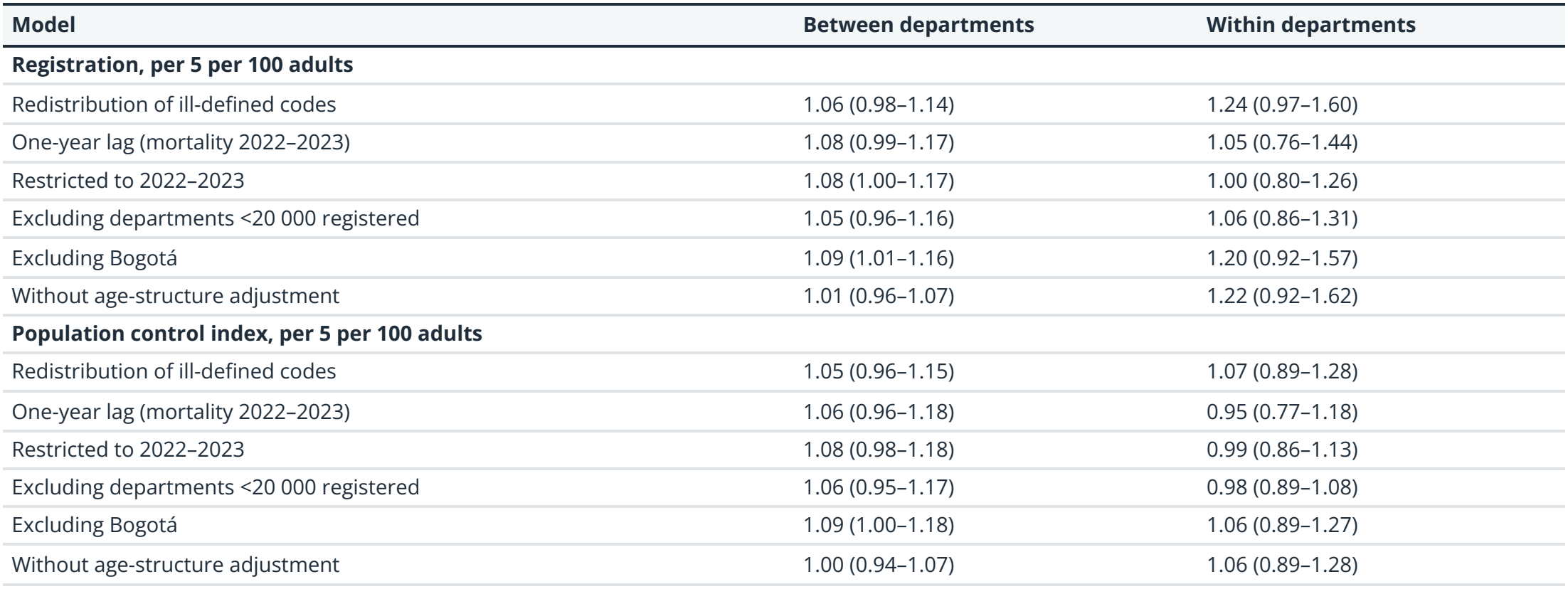
Sensitivity analyses for registration and the population control index: incidence rate ratios (95% CI).

**Table S2.**
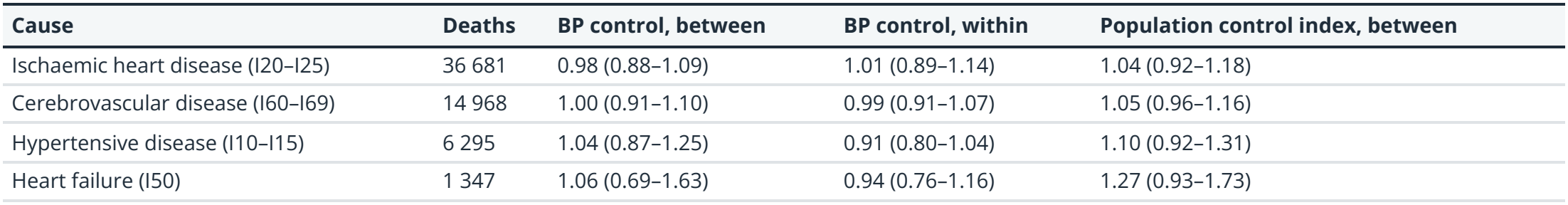
Cause-specific associations, 2021–2023: incidence rate ratios (95% CI).

**Table S3.**
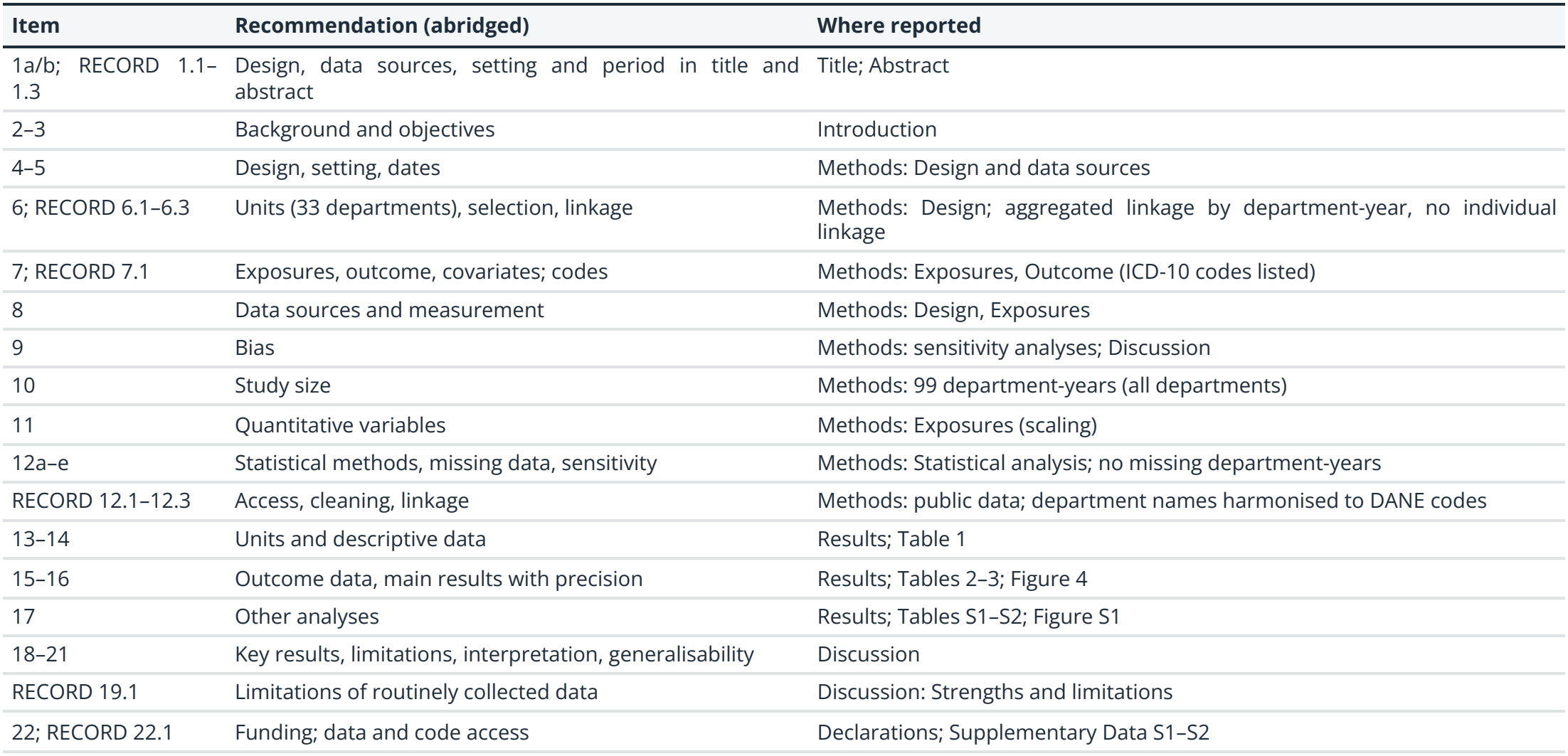
STROBE checklist with RECORD extension items.

**Supplementary Figure S1.**
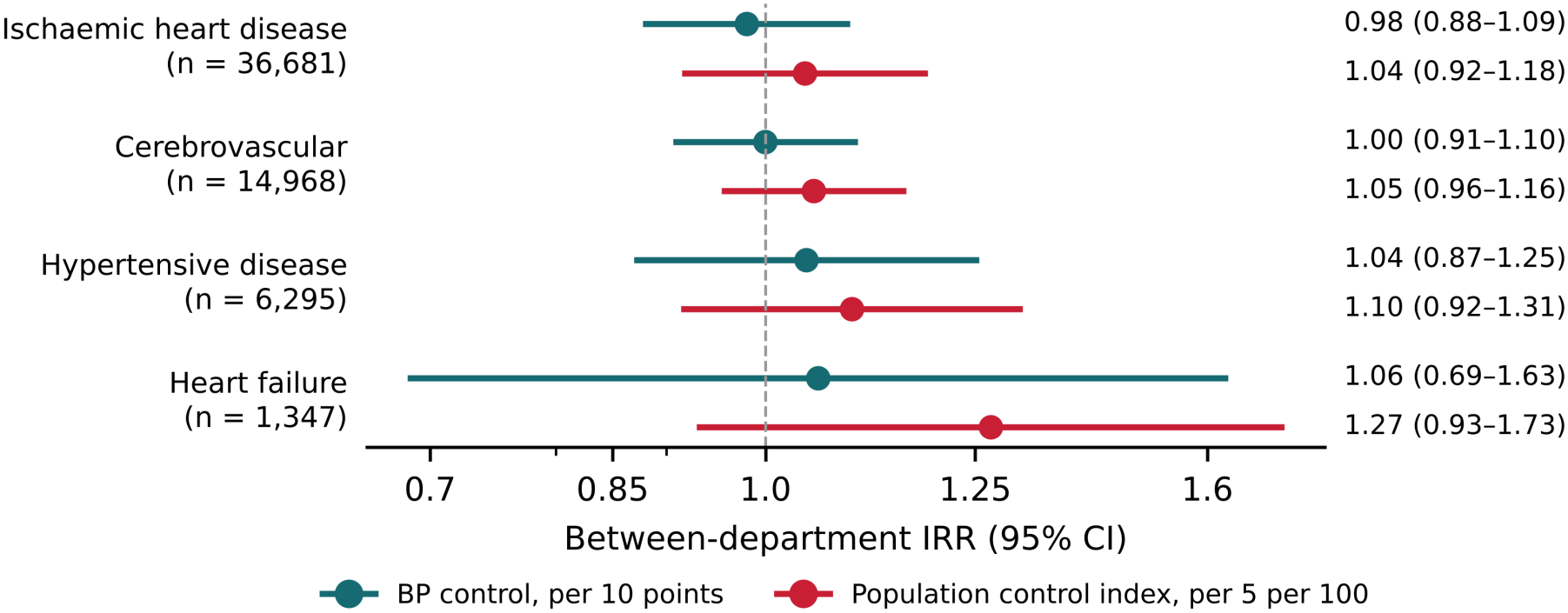
Cause-specific associations. Between-department incidence rate ratios (95% CI) for blood pressure control (per 10 points) and the population control index (per 5 per 100 adults), by cause group, 2021–2023.

