## Supplementary material for "Blood pressure control among registered patients and premature cardiovascular mortality across Colombian departments: the PULSO ecological panel study, 2021–2023": Suplemental

**Table S1.** Sensitivity analyses for registration and the population control index: incidence rate ratios (95% CI).

| **Model** | **Between departments** | **Within departments** |
| --- | --- | --- |
| **Registration, per 5 per 100 adults** |  |  |
| Redistribution of ill-defined codes | 1.06 (0.98–1.14) | 1.24 (0.97–1.60) |
| One-year lag (mortality 2022–2023) | 1.08 (0.99–1.17) | 1.05 (0.76–1.44) |
| Restricted to 2022–2023 | 1.08 (1.00–1.17) | 1.00 (0.80–1.26) |
| Excluding departments <20 000 registered | 1.05 (0.96–1.16) | 1.06 (0.86–1.31) |
| Excluding Bogotá | 1.09 (1.01–1.16) | 1.20 (0.92–1.57) |
| Without age-structure adjustment | 1.01 (0.96–1.07) | 1.22 (0.92–1.62) |
| **Population control index, per 5 per 100 adults** |  |  |
| Redistribution of ill-defined codes | 1.05 (0.96–1.15) | 1.07 (0.89–1.28) |
| One-year lag (mortality 2022–2023) | 1.06 (0.96–1.18) | 0.95 (0.77–1.18) |
| Restricted to 2022–2023 | 1.08 (0.98–1.18) | 0.99 (0.86–1.13) |
| Excluding departments <20 000 registered | 1.06 (0.95–1.17) | 0.98 (0.89–1.08) |
| Excluding Bogotá | 1.09 (1.00–1.18) | 1.06 (0.89–1.27) |
| Without age-structure adjustment | 1.00 (0.94–1.07) | 1.06 (0.89–1.28) |

**Table S2.** Cause-specific associations, 2021–2023: incidence rate ratios (95% CI).

| **Cause** | **Deaths** | **BP control, between** | **BP control, within** | **Population control index, between** |
| --- | --- | --- | --- | --- |
| Ischaemic heart disease (I20–I25) | 36 681 | 0.98 (0.88–1.09) | 1.01 (0.89–1.14) | 1.04 (0.92–1.18) |
| Cerebrovascular disease (I60–I69) | 14 968 | 1.00 (0.91–1.10) | 0.99 (0.91–1.07) | 1.05 (0.96–1.16) |
| Hypertensive disease (I10–I15) | 6 295 | 1.04 (0.87–1.25) | 0.91 (0.80–1.04) | 1.10 (0.92–1.31) |
| Heart failure (I50) | 1 347 | 1.06 (0.69–1.63) | 0.94 (0.76–1.16) | 1.27 (0.93–1.73) |

**Table S3.** STROBE checklist with RECORD extension items.

| **Item** | **Recommendation (abridged)** | **Where reported** |
| --- | --- | --- |
| 1a/b; RECORD 1.1–1.3 | Design, data sources, setting and period in title and abstract | Title; Abstract |
| 2–3 | Background and objectives | Introduction |
| 4–5 | Design, setting, dates | Methods: Design and data sources |
| 6; RECORD 6.1–6.3 | Units (33 departments), selection, linkage | Methods: Design; aggregated linkage by department-year, no individual linkage |
| 7; RECORD 7.1 | Exposures, outcome, covariates; codes | Methods: Exposures, Outcome (ICD-10 codes listed) |
| 8 | Data sources and measurement | Methods: Design, Exposures |
| 9 | Bias | Methods: sensitivity analyses; Discussion |
| 10 | Study size | Methods: 99 department-years (all departments) |
| 11 | Quantitative variables | Methods: Exposures (scaling) |
| 12a–e | Statistical methods, missing data, sensitivity | Methods: Statistical analysis; no missing department-years |
| RECORD 12.1–12.3 | Access, cleaning, linkage | Methods: public data; department names harmonised to DANE codes |
| 13–14 | Units and descriptive data | Results; Table 1 |
| 15–16 | Outcome data, main results with precision | Results; Tables 2–3; Figure 4 |
| 17 | Other analyses | Results; Tables S1–S2; Figure S1 |
| 18–21 | Key results, limitations, interpretation, generalisability | Discussion |
| RECORD 19.1 | Limitations of routinely collected data | Discussion: Strengths and limitations |
| 22; RECORD 22.1 | Funding; data and code access | Declarations; Supplementary Data S1–S2 |

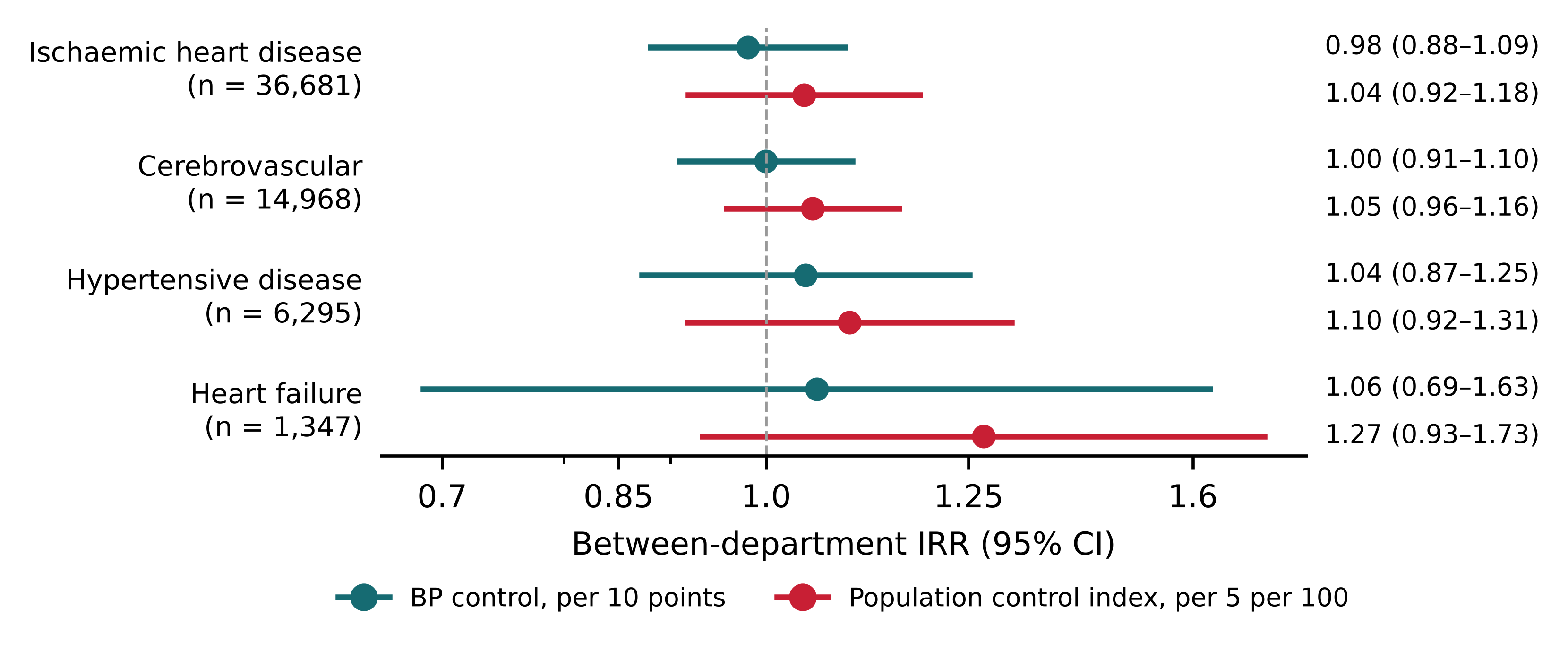

**Supplementary Figure S1. Cause-specific associations.** Between-department incidence rate ratios (95% CI) for blood pressure control (per 10 points) and the population control index (per 5 per 100 adults), by cause group, 2021–2023.
